# AI assistance increases selection of suggested ICD-10 codes without demonstrating improved recovery of omitted codes: a within-chart randomized study with blinded adjudication

**DOI:** 10.64898/2026.12.14.26370446

**Authors:** Santanu Bhattacharya, Krishnan Seshadri, Diya Bhattacharya, Mohammad Tariqul Islam

**Affiliations:** Camera Culture Group, MIT Media Lab, Massachusetts Institute of Technology, Cambridge, MA, USA; Serent Corporation, Brandon, FL, USA; School of Mathematics and Statistics, University College Dublin, Dublin, Ireland; Beth Israel Deaconess Medical Center, Boston, MA, USA

**Keywords:** computer-assisted coding, human–AI interaction, ICD-10-CM, inter-rater agreement, home health

## Abstract

**Objective:** To assess how access to an AI-generated candidate list affects selection of suggested ICD-10-CM codes and recovery of omitted codes.

**Materials and Methods:** Seven certified coders independently reviewed each of 50 home health charts; within each chart, four were randomized to unaided and three to AI-assisted review. In a secondary analysis, blinded adjudicators assessed documentation support and assignability for 421 chart–code pairs from 20 charts.

**Results:** In the adjudicated sample, 67 of 237 strictly supported pairs (28.3%) were absent from the candidate list. Mean selection of supported in-list codes was 78.1% with assistance and 67.1% without it (difference, +11.1 percentage points [pp], 95% CI 3.5 to 17.7). Selection of supported out-of-list codes was 55.7% and 53.9% (difference, +1.9 pp, 95% CI −6.8 to 11.4). The difference between effects was +9.2 pp (bootstrap 95% CI 1.5 to 16.2, randomization P = .12). In an exploratory analysis of 43 pairs, selection of in-list codes judged undocumented increased from 32.0% to 49.2% (+17.2 pp, 95% CI 9.3 to 26.0).

**Discussion:** Access to the list increased selection of supported in-list codes and unsupported suggestions. Among supported codes absent from the list and selected by at least one coder, assisted coders recovered just over half, and the improvement over unaided coding was imprecise. Evidence that the assistance effect differed by list membership was inconclusive.

**Conclusion:** AI candidate lists help coders select supported codes the system proposes. Evaluations should also measure selection of unsupported suggestions and recovery of supported codes the system omits.

**Lay summary:** AI coding tools suggest diagnosis codes that medical coders can accept, reject, or supplement. In this study, seven coders independently reviewed each of 50 home health charts, with some coders seeing AI suggestions for each chart and others working without them. In a sample reviewed by a separate group of coders, access to the list increased the recording of codes that the software suggested and the chart supported. Among supported codes the software had omitted and at least one coder had found, coders using the list recorded just over half. The study could not determine whether access to the list improved recovery of those codes.

## Background and significance

Computer-assisted coding systems use clinical documentation to suggest diagnosis codes for review.^1–3^ Coders can accept or reject suggestions and add codes independently. Candidate-list coverage therefore describes only one part of the workflow. The completeness of the final code set also depends on which omissions coders detect and correct, and which suggestions they accept. Evaluations of these systems usually ask whether the model finds what an expert finds; whether the coder recovers what the model omits is rarely measured, although deployment relies on it.

An incomplete candidate list can affect coding in two ways. Reviewing AI-generated suggestions may influence how coders search clinical records, consistent with findings from studies of decision aids in other fields.^4–9^ Alternatively, both the model and the coder may have difficulty identifying codes that require interpretation of complex documentation. In that case, omissions can persist even when a coder reviews the chart independently. The value of combining human and model judgments depends in part on whether each identifies information the other misses.^10,11^

Agreement measures alone cannot show whether a difference between two code sets reflects an error.^12,13^ Public coding resources such as MDACE, CodiEsp, and MIMIC-IV-Ext-EntityCoding can support model evaluation, but they do not record how coders respond to a candidate list.^14–16^ We examined this question in US home health, where the code set can include multiple diagnoses subject to assignability and sequencing rules, and codes can affect payment under the Patient-Driven Groupings Model.^17^ We compared assisted and unaided coding within the same charts and used blinded adjudication to assess support for sampled chart–code pairs.

## Materials and methods

### Setting and allocation

The study took place at Serent, a US home health coding operation, using Serent’s commercial AI-assisted coding system. The system reads the full chart as exported from the electronic medical record (referral, visit notes, plan-of-care orders, medication list, and coordination notes), converted to text by optical character recognition, with no sections selected in advance. Candidate ICD-10-CM codes are generated by a pipeline combining several fine-tuned open-source language models with a clinical knowledge graph and coding rules; no single model produces the list. The list is unranked and its length varies with the chart, without a cap. One fixed version of the system (Serent v1.0) was used throughout, and coders were shown the codes alone, without evidence snippets. Charts came from the home health agencies the operation serves. The study protocol (version 1.1, August 6, 2026; hereafter, the protocol) and the allocation schedule, generated August 3, 2026, were fixed before coding began on August 19, 2026. Seven certified coders were assigned to review each of 50 charts independently. For each chart, four coders were assigned to unaided review and three to review with the system’s candidate list (Figure 1). The 35 possible four-coder unaided subsets were placed in a uniformly random order and assigned to the first 35 charts. The subsets assigned to charts 1–15 were reused for charts 36–50. Each coder was assigned 28 or 29 unaided charts and 21 or 22 assisted charts. Each coder pair shared 13 to 16 unaided charts. All 350 assignments matched the frozen schedule (Supplementary Methods).

**Figure 1:**
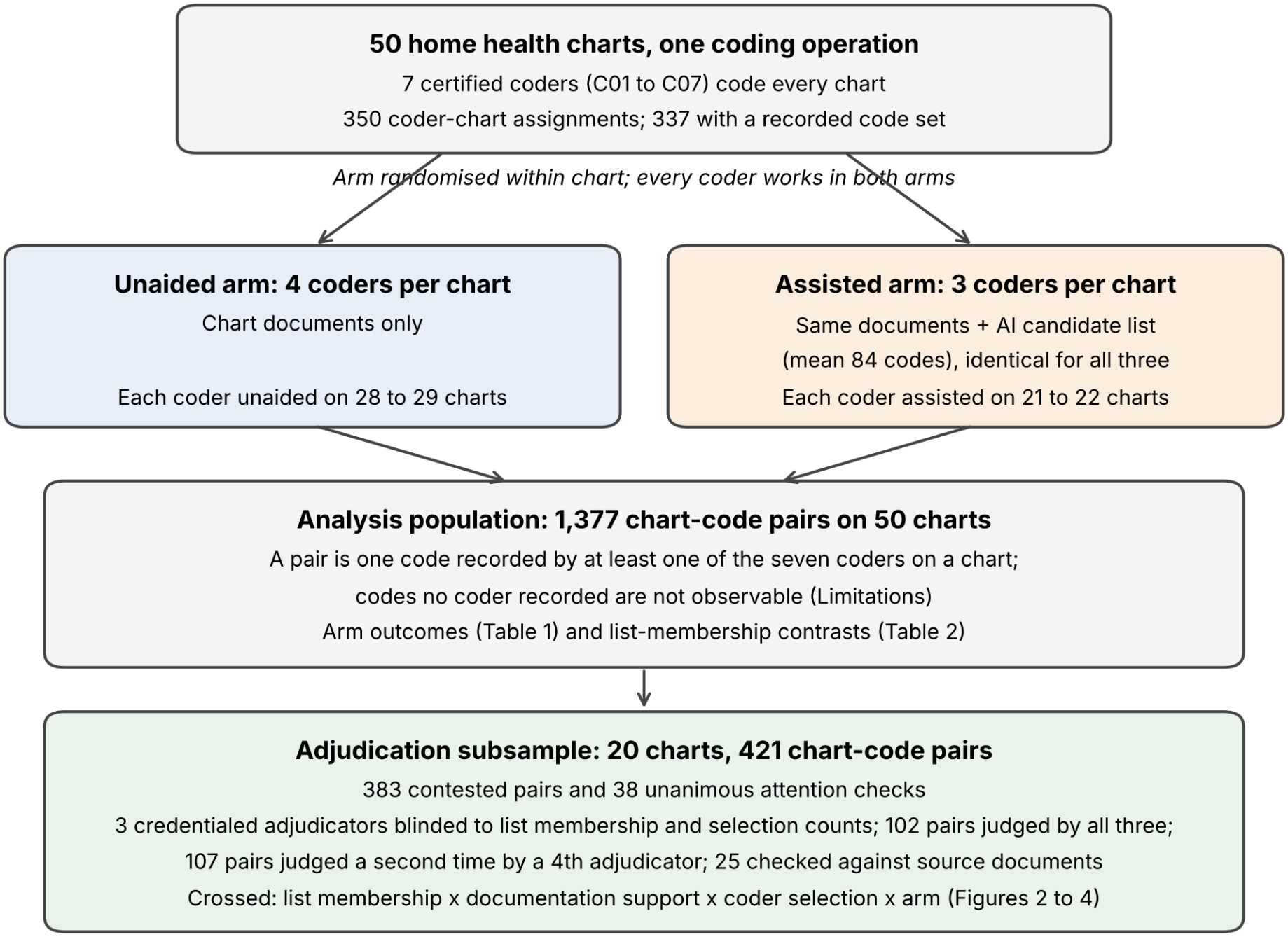
Study design and analysis populations. The full analysis used the observed union of codes across coders for each chart. The adjudication analysis used 421 chart–code pairs from 20 charts selected by the study team before adjudication.

Each coder reviewed a given chart once and could not see other coders’ work. Coders received different charts on a given day, and no chart was reviewed by all seven coders on the same day. For unaided assignments, the coding platform withheld all model-derived content, including the candidate list and document segmentation, at the server rather than in the user interface; audit records captured the condition served.

### Analysis populations

Of 350 assignments, 337 yielded a nonempty final code set. The 13 incomplete assignments (7 assisted and 6 unaided) were left incomplete and excluded from the code-set analyses. Coder C01 accounted for seven incomplete assignments (Supplementary Table S5). Three adjudicated charts had six completed reviews, all missing C01. Sensitivity analyses excluded C01 or the three charts with incomplete reviews.

The union of codes selected by at least one coder on each chart comprised 1,377 distinct chart–code pairs. This set excludes codes selected by no coder, irrespective of whether the model proposed them. Candidate lists contained a mean of 84.1 codes (median 78.5, range 18–178), and coders selected approximately 19 codes per chart. The study team selected 20 of the 50 charts for adjudication on October 31, 2026, before adjudication began; no formal sampling rule was documented. On these charts, all 383 pairs with disagreement among coders were adjudicated, together with 38 of the 200 unanimously selected pairs as attention checks. The adjudicated charts resembled the remaining 30 in pairs per chart (29.2 vs 26.6), the fraction of pairs contested (0.62 vs 0.65), and candidate-list length (87 vs 82 codes). Adjudicated results are descriptive of the adjudicated pairs on these 20 charts and were not weighted to the 50-chart corpus.

### Blinded adjudication

Three credentialed coders who had not participated in study coding assessed whether each sampled code was supported by the chart. They reviewed source documents outside the assisted-coding interface. They were blinded to list membership, original coder selection frequencies, and whether a pair was shared with other adjudicators. Each reviewed 207–209 pairs and all three reviewed a common set of 102.

The initial worksheet offered three responses: supported, unsupported, or unable to determine. During adjudication, a fourth response was added to distinguish documented conditions that could not be coded. All three adjudicators used this response and provided reasons. The 119 recorded reasons involved guideline conflicts (68), historical or resolved conditions (19), and source validity problems (32), chiefly unsigned or out-of-window documents.

To account for differences between documentation support and code assignability, we defined three criteria for counting a pair as supported. The strict rule required documentation of the condition in an eligible source and assignability under coding guidelines. The restricted lenient rule also counted documented episodes classified as unassignable because of guideline conflicts or historical status, while retaining the source eligibility requirement. The unrestricted lenient rule counted all documented conditions, including those recorded only in ineligible sources. Majority judgment resolved the shared pairs for the main analysis.

After disagreement was observed on the common set, a fourth credentialed coder independently re-reviewed the 107 pairs initially assessed only by the adjudicator whose ratings differed most from the other two. The fourth reviewer used the same worksheet and blinding and was unaware of the earlier assessment. The main analysis required both determinate judgments to support a pair under the relevant rule. An unable-to-determine response deferred to the other judgment. A separate external credentialed coder audited disputed source validity by checking whether conditions appeared in signed, dated, in-window documents. Sensitivity analyses varied the rules for shared and re-reviewed pairs.

### Outcomes

The protocol prespecified coding accuracy against an independent source-first reference on 30 charts, review time, and the between-arm difference in Fleiss’ κ with the unaided arm subsampled to three coders. The protocol-prespecified source-first accuracy endpoint was not completed because of the time and cost of independent certified-coder review and therefore could not be evaluated. We report review time and agreement. Pairwise Jaccard overlap, exact set match, principal-code agreement, and codes per chart were specified before analysis of the arm data.

For the secondary analysis, blinded adjudication assessed sampled codes already selected by at least one coder. The adjudicated outcomes specified before review were the proportion supported by list membership, mean selection among supported pairs, and assisted–unaided differences in selection. For each pair, we calculated the fraction of coders in each arm who selected the code, then averaged across pairs within each stratum. The interaction is the assisted–unaided difference for supported in-list codes minus the corresponding difference for supported out-of-list codes. The re-review resolution rules, document audit, sensitivity analyses, and coder-level models were specified after the adjudicator disagreement was observed. The analysis plan was unregistered.

### Statistical analysis

We used chart-level cluster bootstraps for 95% confidence intervals (10,000 draws for full-corpus outcomes and 4,000 for adjudicated outcomes and the matched-coder κ analysis). We assessed the coverage estimate with a leave-one-chart-out jackknife.^18^ Randomization inference used 200,000 draws that reordered the 35 unaided subsets and applied the original repetition rule. Additional reference distributions conditioned on achieved per-coder balance or used allocations with the observed chart and coder margins; the schedule was accepted as drawn, so the unconditioned distribution is primary (Supplementary Methods, with chain diagnostics). All three arm statistics, including the interaction, were evaluated against the allocation-based reference distribution under the sharp null of no assistance effect, with selections held fixed. The bootstrap interval describes uncertainty in the estimated difference between effects.

We assessed adjudicator agreement with pairwise Cohen’s κ and percentage agreement for the four response categories, strict support, and documentation status.^19^ Supporting coder-level analyses used conditional logistic regression with chart–code fixed effects, Bayesian logistic regression with chart, coder and pair random intercepts, and generalized estimating equations (GEE) clustered by chart (Supplementary Table S3). Analyses examined 1,640 coder–pair observations for strictly supported pairs and 9,508 for the full corpus. As a check on model-based tests with 20 clusters, a wild cluster bootstrap-t (Webb weights, 9,999 draws, charts as clusters) was applied to a pair-level linear model of the assisted–unaided selection difference on list membership.¹⁸ Other sensitivity analyses varied adjudication rules, matched chart–code pairs on code frequency, subsampled unaided coders, and repeated contrasts after excluding singleton pairs or restricting to pairs selected in both arms.

### External coverage analysis

We estimated coverage on CodiEsp-D using published per-code probabilities from six fine-tuned transformer models, with five seeds per model.^15,20^ The test set contained 250 Spanish clinical cases and 2,842 expert-assigned codes. For each model, we took the maximum score across fragments within a case and averaged across seeds. The coverage gap at list size K was the fraction of reference codes absent from the top K scores. Reference codes outside the 2,194-code training and development label space were counted as omitted at every K. We used 2,000 case-level bootstrap resamples for confidence intervals (Supplementary Methods; Supplementary Table S7).

### Data handling

Coder and adjudicator identities were pseudonymized. Patient identifiers, record numbers, and clinical narrative were not extracted. Adjudicators reviewed charts under the operation’s existing access controls. An independent institutional review board determined that the study did not constitute human subjects research.

## Results

### Candidate-list coverage and pooled coder selection

Of 237 adjudicated pairs meeting the strict support rule, 67 were absent from the candidate list (28.3%, 95% CI 21.9% to 35.5%). The omission rate was 29.4% (60/204, 95% CI 21.8% to 37.6%) among strictly supported contested pairs and 21.2% (7/33) among supported unanimous checks. The corresponding estimates were 29.2% under the restricted lenient rule (89/305, 95% CI 23.1% to 35.7%) and 27.8% under the unrestricted lenient rule (93/334, 95% CI 21.7% to 34.5%). Eighteen of 20 charts had at least one supported out-of-list code. The median chart-level omission fraction was 33% (IQR 20%–38%). The jackknife interval for the pooled estimate was 21.1% to 35.4% (Supplementary Table S4).

Under the strict rule, 59.9% of sampled in-list pairs and 48.9% of out-of-list pairs were supported (difference, 11.0 pp, 95% CI −0.5 to 19.3). The support-rate difference was 11.1 pp (95% CI 0.1 to 19.2) under the restricted lenient rule and 17.0 pp (95% CI 8.3 to 23.3) under the unrestricted rule. Among strictly supported pairs, the mean fraction of coders selecting a code was 71.9% in list and 54.5% out of list (difference, 17.4 pp, 95% CI 10.4 to 23.5). Selection gaps were 13.9 pp (95% CI 8.8 to 20.3) and 11.8 pp (95% CI 7.1 to 17.3) under the restricted and unrestricted lenient rules, respectively (Figure 2).

**Figure 2:**
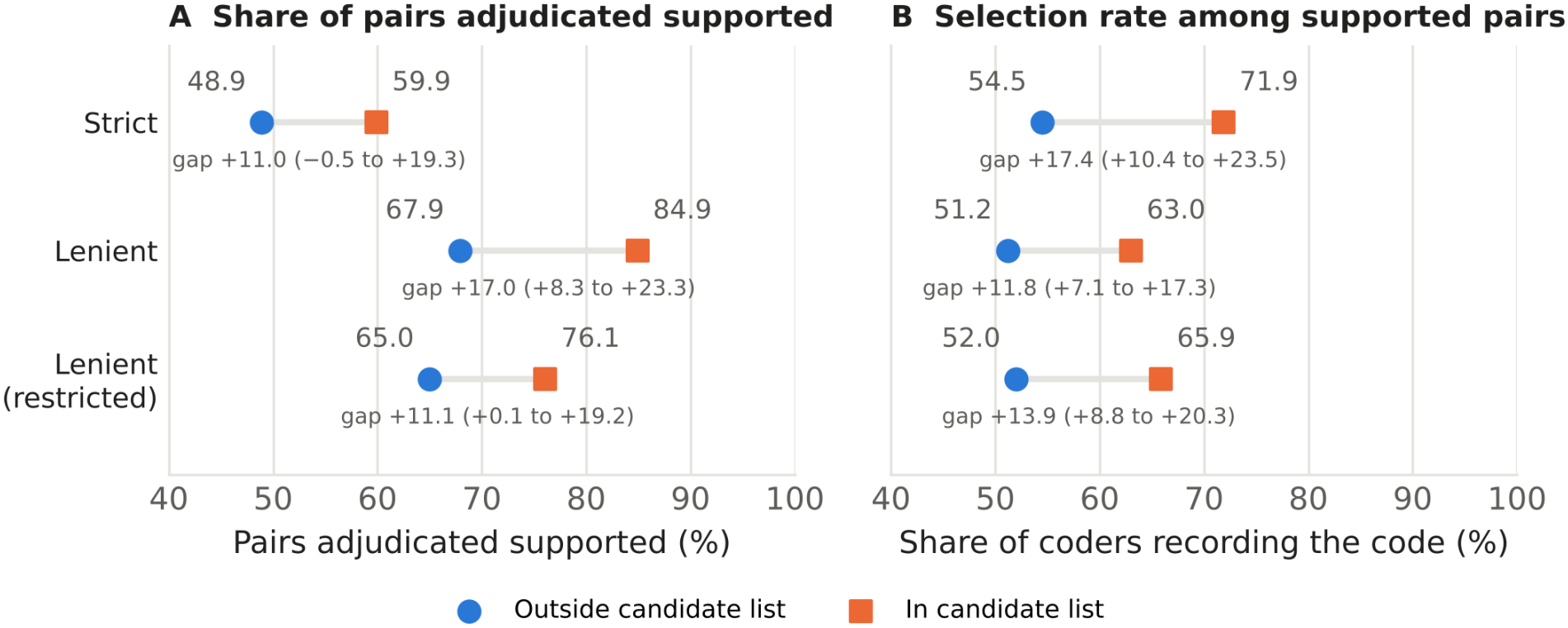
Adjudicated support and coder selection by list membership. Panel A shows the percentage of adjudicated pairs classified as supported. Panel B shows the mean percentage of coders selecting a pair among supported pairs. Each panel compares 284 in-list and 137 out-of-list pairs or their supported subsets, as applicable. Error bars are 95% chart-level bootstrap intervals.

The pooled selection gap favored in-list codes across the alternative adjudication rules (Figure 3). Matching on code frequency in the full corpus yielded a 14.2-pp gap (95% CI 8.2 to 20.1).

**Figure 3:**
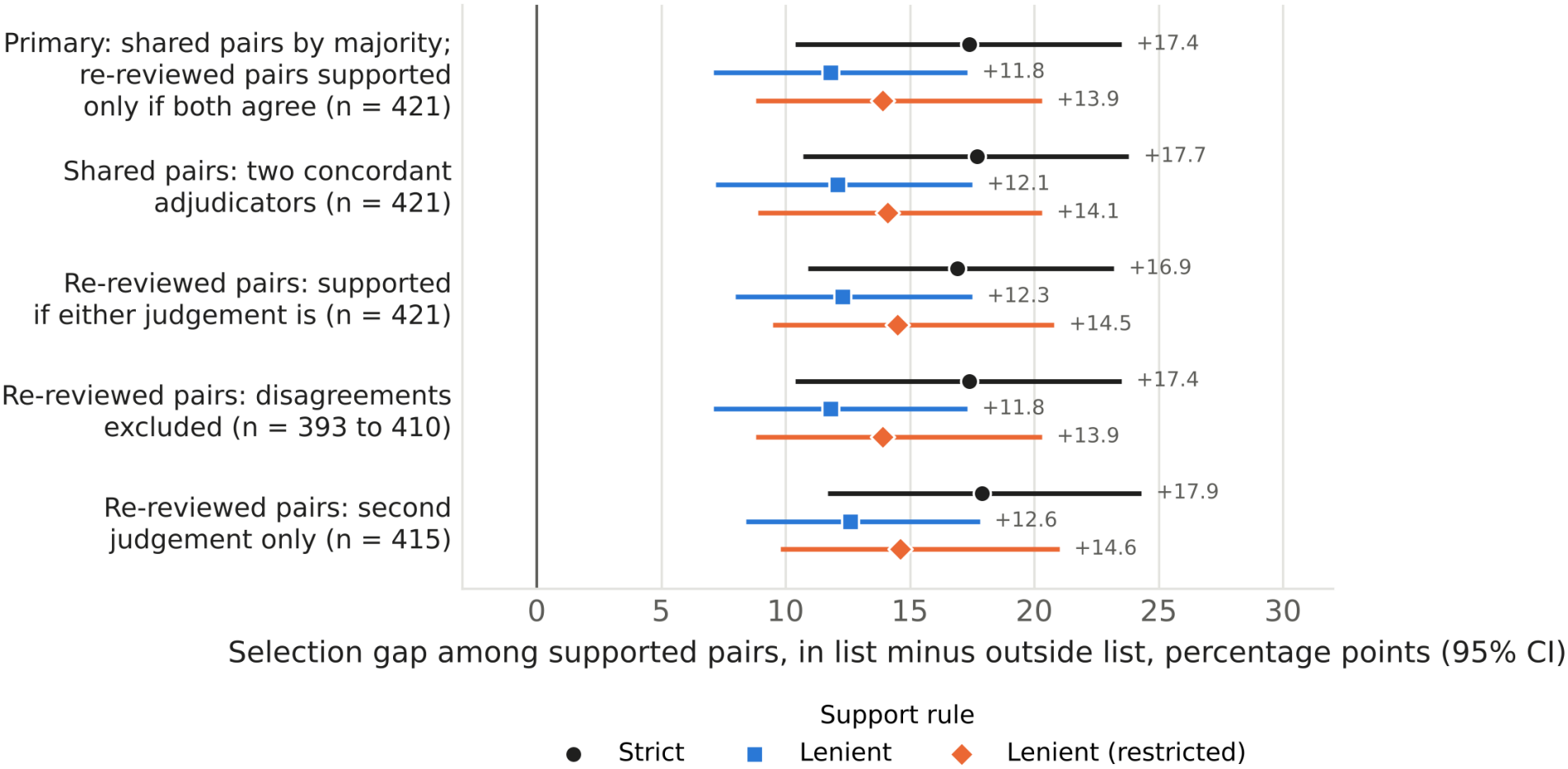
Sensitivity of the pooled selection gap to adjudication rules. Points are in-list minus out-of-list differences in mean selection among supported pairs. The analysis varies the definition of support and the treatment of shared and re-reviewed pairs. Intervals are 95% chart-level bootstrap intervals.

**Figure 4:**
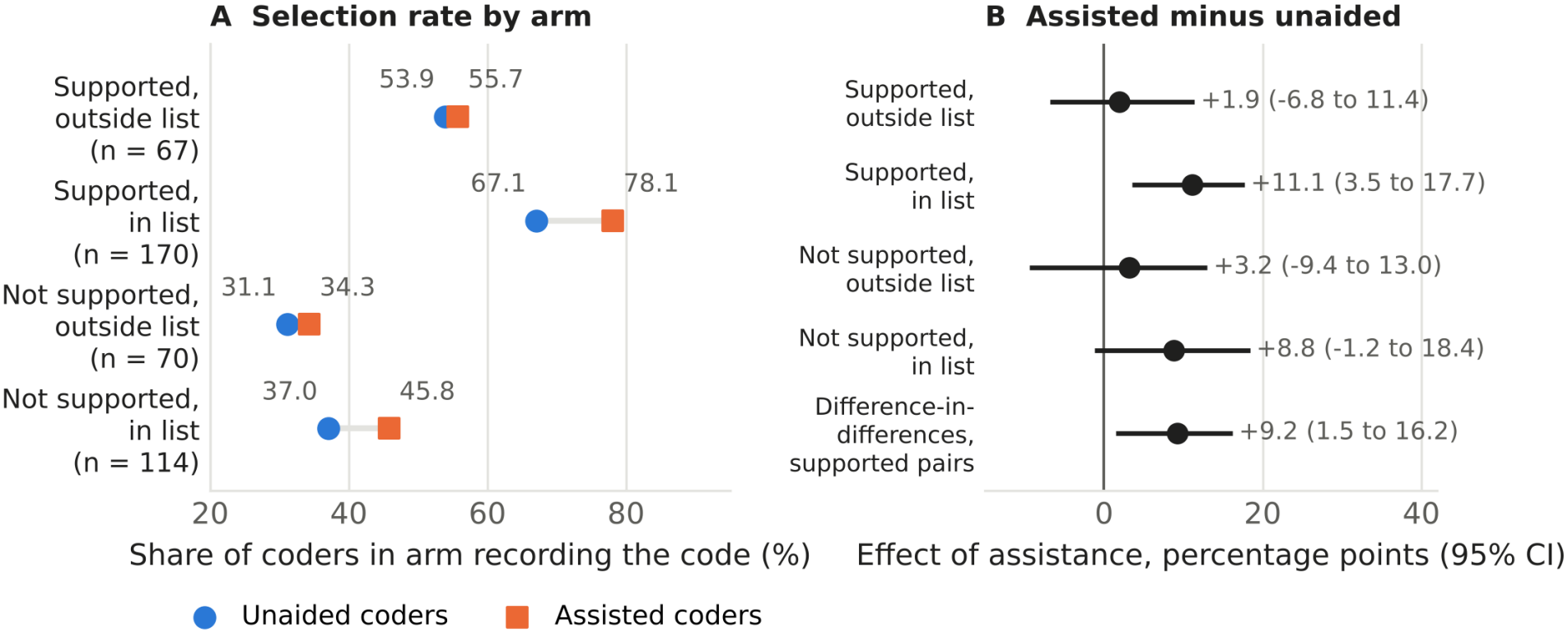
Selection rates and arm differences under the strict support rule. Panel A shows the mean percentage of coders recording a pair in each arm. Panel B shows assisted minus unaided differences and 95% chart-level bootstrap intervals. The bottom row compares the two arm differences among supported pairs.

**Figure 5:**
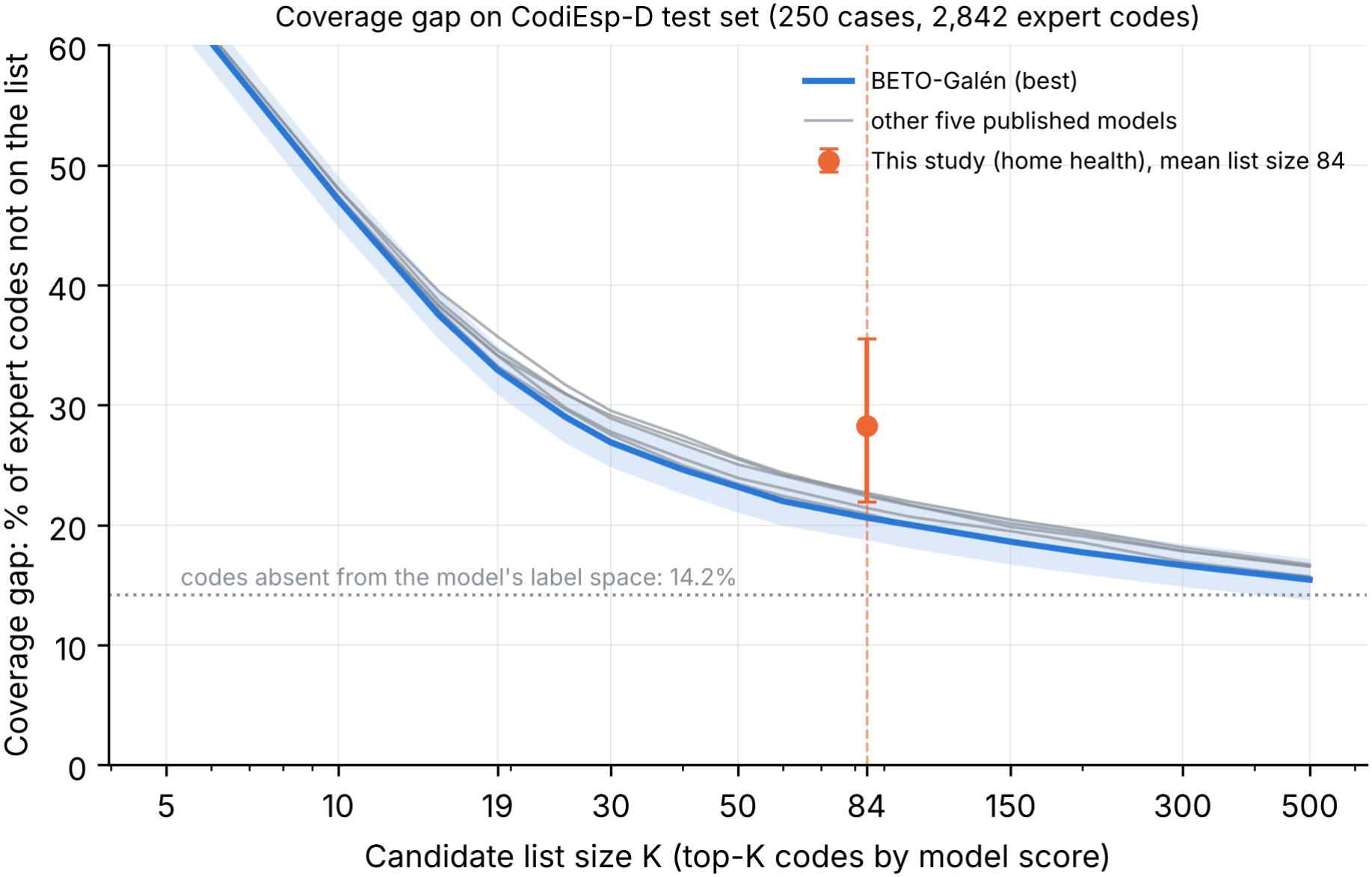
Coverage gap on CodiEsp-D and descriptive comparison with the home health study. The CodiEsp curves use fixed-length ranked lists for 250 cases and 2,842 reference codes. The shaded band is the 95% case-level bootstrap interval for BETO-Galén. The horizontal dotted line marks the out-of-label-space fraction. The orange marker places the home health comparison at 84, approximately the mean length of its variable-length lists. The two studies used different reference sets.

### Selection of supported codes by study arm

Among 170 strictly supported in-list pairs across 20 charts, mean selection was 78.1% with assistance and 67.1% without assistance (difference, +11.1 pp, 95% CI 3.5 to 17.7, randomization P = .003). Among 67 strictly supported out-of-list pairs across 18 charts, selection was 55.7% with assistance and 53.9% without assistance (difference, +1.9 pp, 95% CI −6.8 to 11.4, randomization P = .73). The estimated interaction was +9.2 pp (bootstrap 95% CI 1.5 to 16.2, allocation-based P = .12). The two inferential procedures answer different questions and need not agree. The bootstrap interval describes sampling variability of the estimated difference under chart resampling. The allocation-based randomization test evaluates the interaction statistic under the sharp null of no assistance effect, re-drawing arm labels under the design with every coder’s selections held fixed; it is the primary randomization-based inference, and it does not separately test the narrower null of equal assistance effects across list-membership strata. The interaction is therefore reported as inconclusive. Model-based tests of the interaction alone gave smaller P values (wild cluster bootstrap-t P = .022; Supplementary Table S3), whereas the design-based test of the sharp null gave P = .12. The in-list versus out-of-list gap was 13.2 pp in the unaided arm (95% CI 5.1 to 21.1) and 22.4 pp in the assisted arm (95% CI 15.0 to 28.7).

Under the restricted lenient rule, the arm differences were +10.0 pp in list (95% CI 3.3 to 16.3), +2.8 pp out of list (95% CI −6.7 to 10.6), and +7.2 pp for the interaction (95% CI −0.2 to 15.9). Under the unrestricted lenient rule, the corresponding estimates were +8.9, +2.8, and +6.1 pp (interaction 95% CI −1.1 to 14.9). Across alternative resolutions of re-reviewed pairs, in-list effects ranged from +10.7 to +11.8 pp and out-of-list effects from +1.9 to +4.8 pp. The in-list, out-of-list, and interaction estimates were +13.1, +2.1, and +11.0 pp for contested pairs alone, +12.1, +2.3, and +9.8 pp after removing singleton selections, +13.4, +1.1, and +12.3 pp among pairs selected in both arms, and +12.1, +1.8, and +10.3 pp after excluding the three charts with incomplete reviews. Excluding C01 yielded +8.6 pp in list (95% CI 2.7 to 13.4), +2.7 pp out of list (95% CI −6.7 to 13.5), and +5.9 pp for the interaction (95% CI −5.0 to 15.7). Intervals for every sensitivity analysis are in Supplementary Table S6.

The supporting coder-level models estimated positive interactions on the log-odds scale among strictly supported pairs. The estimates were +0.69 (SE 0.27) for conditional logistic regression, +0.66 (posterior SD 0.13) for the Bayesian model, and +0.50 (SE 0.14) for GEE. The corresponding out-of-list estimates were +0.10 (SE 0.22), −0.02 (posterior SD 0.11), and +0.08 (SE 0.19). Six of seven coders selected supported in-list codes more often with assistance, six of seven showed the unaided in-list versus out-of-list gap, and five showed both; the out-of-list estimate was positive for three coders and negative for four (Supplementary Table S2). In the full corpus the GEE interaction was +0.17 (P = .047), and the out-of-list effect was +0.05 (P = .50).

### Agreement and code volume

Assisted coders recorded 0.95 additional codes per chart on average (95% CI 0.41 to 1.56). The confidence intervals for differences in agreement and review time included zero (Table 1). Across all observed pairs, the selection difference was +3.4 pp for in-list codes and +0.1 pp for out-of-list codes (Table 2). In an exploratory 43-pair analysis, selection of in-list codes classified as having undocumented conditions increased from 32.0% to 49.2% (+17.2 pp, 95% CI 9.3 to 26.0). For the broader strict-rule category of in-list pairs that did not meet support criteria, the difference was +8.8 pp (95% CI −1.2 to 18.4).

**Table 1.** Arm outcomes across 50 charts.

| Outcome | Unaided | Assisted | Difference | 95% CI |
|---|---|---|---|---|
| Fleiss’ κ (three coders per arm) | 0.46 | 0.47 | +0.01 | −0.14 to +0.16 |
| Jaccard overlap (%) | 71.4 | 71.3 | −0.1 | −6.9 to +6.7 |
| Exact set match (%) | 16.3 | 10.9 | −5.4 | −15.3 to +5.4 |
| Principal code agreement (%) | 75.5 | 70.7 | −4.8 | −17.0 to +7.5 |
| Review time (min) | 30.5 | 32.7 | +2.2 | −1.2 to +5.8 |
| Codes per chart | 18.28 | 19.22 | +0.95 | +0.41 to +1.56 |

Differences are assisted minus unaided. The Fleiss’ κ analysis used 4,000 bootstrap resamples, with unaided coders subsampled within each resample. κ with all four unaided coders was 0.46. Review time excludes the top 5% of spans (>85 minutes), which the study identified as overnight gaps.

**Table 2.** Selection rates by list membership across all observed chart–code pairs.

| List membership | Unaided | Assisted | Difference (95% CI) |
|---|---|---|---|
| In list (n = 1,008) | 71.6% | 75.1% | +3.4 (+1.1 to +5.8) |
| Out of list (n = 369) | 50.0% | 50.1% | +0.1 (−3.8 to +3.8) |
| Difference between effects |  |  | +3.3 (−1.3 to +8.0) |

Differences are assisted minus unaided. The Fleiss’ κ analysis used 4,000 bootstrap resamples, with unaided coders subsampled within each resample. κ with all four unaided coders was 0.46. Review time excludes the top 5% of spans (>85 minutes), which the study identified as overnight gaps.

Differences are in percentage points. Selection is the mean proportion of coders per arm who recorded the pair.

### Candidate-list coverage on CodiEsp

At K = 84, BETO-Galén omitted 20.6% of expert reference codes (95% CI 18.8% to 22.6%). The other five models omitted 20.9%–22.7%. BETO-Galén omitted 32.9% at K = 19 and 15.4% at K = 500. Of 2,842 reference codes, 403 (14.2%) were outside the models’ label space. Another 6.4 pp were within the label space but below the top-84 cutoff for BETO-Galén.

### Adjudicator agreement

On 102 common pairs, four-category κ was 0.77 for A1 versus A2 and 0.43–0.44 for comparisons with A3 (Table 3; confusion matrices in Supplementary Table S1). A3 departed from the other two adjudicators on 19% of in-list pairs and 47% of out-of-list pairs (Fisher exact P = .008). On the 107 re-reviewed pairs, κ between A3 and A4 was 0.04 across four categories and 0.05 for strict support status.

**Table 3.** Pairwise adjudicator agreement.

| Adjudicator pair | Pairs | Four categories | Strict support | Documentation |
|---|---|---|---|---|
| A1 vs A2 | 102 | 0.77 (87.3%) | 0.80 (90.2%) | 0.78 (91.2%) |
| A1 vs A3 | 102 | 0.43 (66.7%) | 0.60 (80.4%) | 0.24 (74.5%) |
| A2 vs A3 | 102 | 0.44 (66.7%) | 0.60 (80.4%) | 0.40 (79.4%) |
| A3 vs A4 | 107 | 0.04 (42.1%) | 0.05 (52.3%) | 0.38 (85.0%) |

A3 identified 25 pairs for which the condition appeared only in an unsigned referral. A4 initially classified 21 of those pairs as supported. The source audit found no signed, dated, in-window documentation for these 25 pairs. Replacing A4’s classifications for those pairs with the audit result yielded four-category concordance of κ = 0.42 (Supplementary Table S1); because the two ratings then share a common source-validity determination, this value is not an independent agreement estimate, and κ = 0.04 is the reliability estimate for the re-reviewed subset. Of the 69 judgements the four adjudicators made on the 38 unanimous attention-check pairs (20, 20, 20 and 9 pairs respectively), 64 were “supported”.

Values are Cohen’s κ (percentage agreement). Strict support compares the supported category with all other responses. Documentation pools supported with documented but unassignable. All values are independent ratings before the source audit.

The proportion classified as supported increased with the number of original coders selecting the pair, from 29.1% among pairs selected by one coder to 85.3% among pairs selected by seven (Figure 6). A leave-one-coder-out consensus benchmark agreed with the held-out coder on 81.9% of pairs (95% CI 77.6% to 85.1%). The benchmark measures agreement with coder selections.

**Figure 6:**
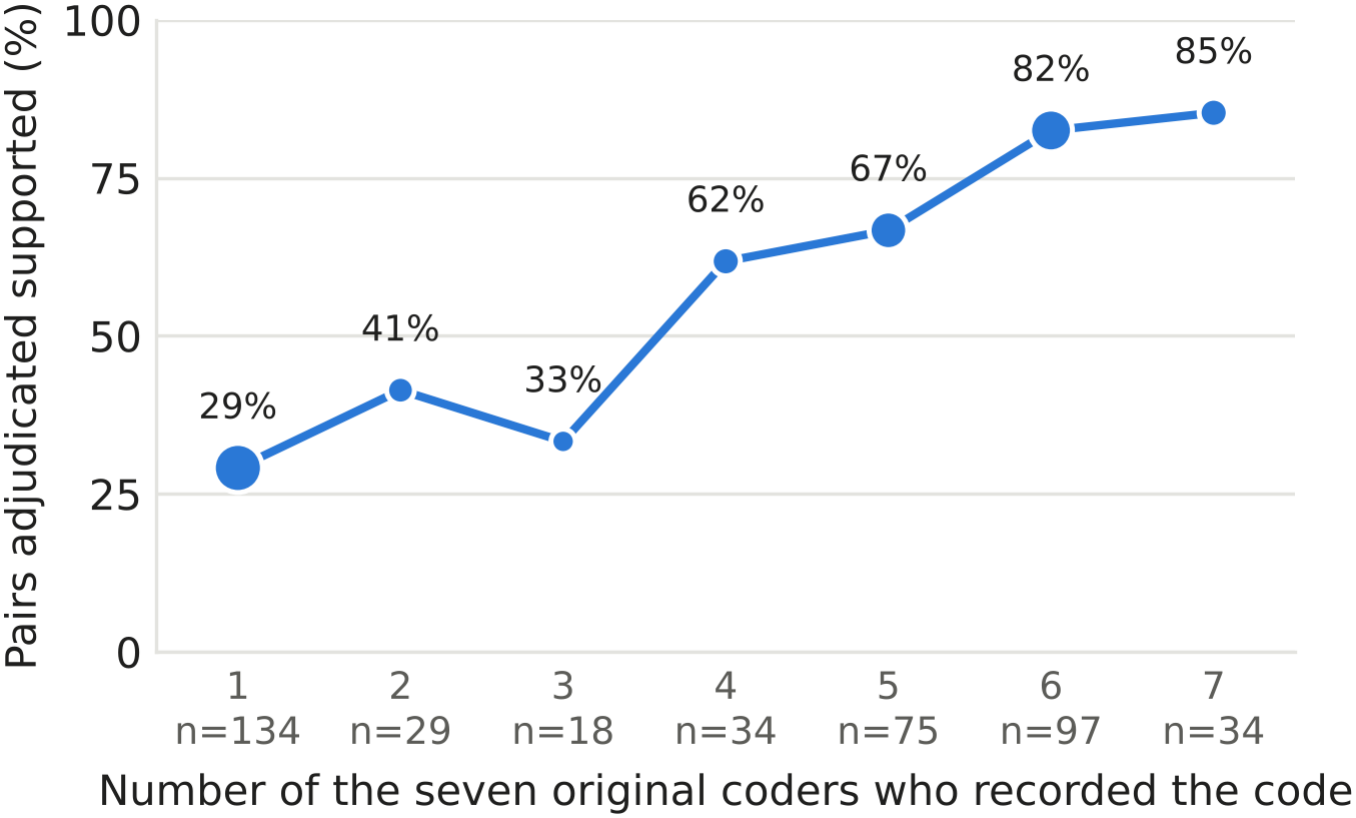
Strict support by number of original coders selecting a chart–code pair. Marker area is proportional to the number of adjudicated pairs in each group. The selection count is the number of original coders who recorded the code for the chart.

## Discussion

In this study, access to the AI candidate list increased the selection of supported codes on that list. Assisted coders also added supported codes that the model omitted: among such codes selected by at least one coder, the mean selection rate was 55.7%. The corresponding unaided rate was 53.9%, and the confidence interval for the difference included both decreased and increased recovery. Evidence that the effect of assistance differed by list membership was inconclusive. The estimated interaction was also sensitive to coder C01: excluding this coder reduced it from +9.2 to +5.9 pp, with an interval spanning zero. The positive in-list assistance effect nevertheless persisted, whereas the out-of-list effect remained uncertain.

Unaided coders selected supported codes on the model’s list more often than supported codes outside it. Because unaided coders could not see the candidates, this gap is compatible with shared difficulty identifying some codes from the record. Differences in documentation salience, source location, or coding complexity could contribute. Carryover is an alternative explanation: coders may have learned on assisted charts which codes the model tends to propose. Two observations limit but do not exclude it. The unaided gap was similar in the first and second halves of each coder’s sequence (12.9 vs 13.3 pp; difference 0.4 pp, 95% CI −22.5 to 24.6), and every coder received an assisted chart among their first five, so no pre-exposure period exists for comparison. The study did not identify the cause of the unaided gap or establish that exposure to suggestions displaced independent chart review. Prior work on automation bias and complementary human–AI performance provides hypotheses for testing those mechanisms.^4–11^

Assisted coders recorded about one additional code per chart on average. The exploratory analysis of unsupported suggestions indicates why code volume alone is an insufficient measure of benefit. The additional selections may include codes backed by the documentation and codes that fail support criteria. The study also found substantial variation among adjudicators, particularly for source validity and assignability. Independent coding, written criteria, and explicit resolution of disagreements are important when evaluating coding accuracy.^12,13,14,21^

The CodiEsp analysis illustrates two sources of list omissions: reference codes outside the label space and eligible codes ranked below the display cutoff. CodiEsp used published Spanish clinical cases and an expert reference, whereas the home health analysis used working charts and adjudication of codes previously selected by study coders. The public analysis quantifies model coverage only. Post-deployment monitoring can help locate gaps in model coverage, but estimating the frequency of supported omissions and their recovery requires independent reference coding.^22,23^

Four implications follow for the design of assisted coding; the first is supported by these data and the other three are hypotheses this study did not test. First, candidate-list coverage and coder recovery of omitted codes should be measured separately, through adjudication of codes absent from the list, since neither agreement nor code volume reveals them. Second, if coders and models share difficulty with the same codes, a differently constructed source of candidates may matter more than further review. Third, gating suggestions by source-document validity would have removed the 25 codes derived only from unsigned or out-of-window referrals before review. Fourth, shorter ranked lists and explicit prompts for absent codes may reduce anchoring; neither intervention was tested here.

## Limitations

The adjudicated sample was drawn from codes selected by at least one study coder and enriched for contested pairs. Assistance could affect which codes entered this sample. Restricting to codes seen in both arms or excluding singleton selections changes the observed sample but retains conditioning on coder output. As a result, the 28.3% omission estimate applies to the adjudicated pairs that met strict support criteria. The omission rate against an independently enumerated set of assignable codes remains unknown. The prespecified accuracy endpoint could not be evaluated.

The adjudication response categories changed during review, and the fourth assessment and resolution rules followed observation of inter-rater disagreement. Agreement was weakest in the re-reviewed subset (κ = 0.04), and disagreement was associated with list membership. Sensitivity analyses show how results change under alternative rules, but common judgment errors across adjudicators could remain. Assignability under the strict definition also does not establish that every supported code was required for the episode.

The secondary analysis included only 20 charts, selected without a documented sampling rule, with 67 supported out-of-list pairs from 18 charts. Thirteen reviews were incomplete in the full study, seven of them from coder C01, and experience with one condition could influence a coder’s behavior in the other condition on later charts. The Bayesian mixed model was fitted by variational approximation, which can understate posterior uncertainty; the conditional logistic and bootstrap results do not depend on it. Results come from one operation, one AI system, and one clinical domain.

## Conclusion

In the adjudicated sample, access to AI suggestions increased selection of supported codes on the candidate list. Among supported codes absent from the list that had been selected by at least one study coder, assisted coders selected just over half, and the estimated improvement over unaided recovery was uncertain. Direct measurement of which supported codes a system omits and which omissions coders recover can inform evaluations of assisted coding.

## Statements

## Data availability

The coding records analyzed are operational data from a commercial coding operation and contain protected health information; they cannot be shared. Analysis code, the de-identified pair-level adjudication dataset (one row per chart–code pair with list membership, per-arm selection counts and each adjudicator’s judgement; chart identifiers replaced by study indices, free-text reasons removed), the coder-level model scripts and the CodiEsp coverage scripts are available for review at submission through an anonymised repository (https://anonymous.4open.science/r/jamia-review-deposit-04D6/) and will be deposited with a DOI on acceptance.

## Ethics

The study is a secondary analysis of operational coding records held by Serent Corporation under its business-associate agreements with the home health agencies it serves. Charts were accessed only by the coders and adjudicators within the operation’s access-controlled environment; no patient identifiers, record numbers or clinical narrative were extracted, and the analysis tables contain only chart indices, codes, arms, timestamps and adjudicator judgements. Coders and adjudicators are pseudonymized throughout. Sterling IRB (Atlanta, GA) reviewed the study materials and determined on December 4, 2026, that the study does not constitute human subjects research (IRB ID 18344-SBhattacharya01); its ethical evaluation found no apparent violation of human subject protections.

## Author contributions

SB: conceptualization, methodology, formal analysis, software, visualization, writing (original draft). KS: investigation (study operations, coder and adjudicator recruitment, randomization schedule execution, source-document audit coordination), resources, data curation, writing (review and editing). DB: methodology (statistical tests, data collection framework and experimental design), formal analysis (review), writing (review and editing). MTI: methodology (study design and analysis plan review), writing (review and editing). All authors approved the final manuscript.

## Acknowledgments

We thank the seven coders and four adjudicators who took part, the external certified coder who performed the independent source-document audit, and Pavan Purushotham for generating and executing the randomization schedule and coordinating the adjudication rounds. Claude (Anthropic, accessed through claude.ai during 2026) was used under the authors’ direction for literature search and partial draft analysis; the authors specified the analyses, reviewed and verified all code and every result, edited the text, and take full responsibility for the content.

## Supplementary material

Supplementary material to: AI assistance increases selection of suggested ICD-10 codes without demonstrating improved recovery of omitted codes: a within-chart randomized study with blinded adjudication

**Supplementary Table S1.** Confusion matrices between adjudicator pairs. Rows: first adjudicator of the pair; columns: second. Row and column totals equal the number of shared cells; κ values in Table 3 are reconstructible from these matrices. One shared cell on which A2 left the response blank is counted as “unable to tell”. S = supported; SBNA = supported but not assignable; NS = not supported; U = unable to tell. A1 to A3 judged the 102 shared cells; A4 judged A3’s 107 exclusive cells (shown before the document audit, which moved 21 of A4’s “supported” and 2 “not supported” to SBNA).

| **A1 vs A2** (n = 102; κ four options 0.77, supported vs not 0.80, documented vs not 0.78) |  |  |  |  |
| A1 A2 | S | SBNA | NS | U |
|---|---|---|---|---|
| S | 55 | 1 | 4 | 0 |
| SBNA | 2 | 12 | 1 | 0 |
| NS | 3 | 1 | 22 | 1 |
| U | 0 | 0 | 0 | 0 |
| **A1 vs A3** (n = 102; κ four options 0.43, supported vs not 0.60, documented vs not 0.24) |  |  |  |  |
| A1 A3 | S | SBNA | NS | U |
| S | 49 | 5 | 6 | 0 |
| SBNA | 2 | 12 | 1 | 0 |
| NS | 7 | 12 | 7 | 1 |
| U | 0 | 0 | 0 | 0 |
| **A2 vs A3** (n = 102; κ four options 0.44, supported vs not 0.60, documented vs not 0.40) |  |  |  |  |
| A2 A3 | S | SBNA | NS | U |
| S | 49 | 8 | 3 | 0 |
| SBNA | 3 | 10 | 1 | 0 |
| NS | 6 | 11 | 9 | 1 |
| U | 0 | 0 | 1 | 0 |
| **A3 vs A4, inter-rater reliability** (n = 107; κ four options 0.04, supported vs not 0.05, documented vs not 0.38) |  |  |  |  |
| A3 A4 | S | SBNA | NS | U |
| S | 30 | 19 | 1 | 2 |
| SBNA | 24 | 11 | 3 | 1 |
| NS | 5 | 4 | 4 | 3 |
| U | 0 | 0 | 0 | 0 |
| **A3 vs A4, audit-adjusted concordance** (n = 107; A4’s judgement on the 25 audited cells replaced by the audit result, SBNA; κ four options 0.42, supported vs not 0.43, documented vs not 0.43. Not an inter-rater reliability estimate.) |  |  |  |  |
| A3 A4 | S | SBNA | NS | U |
| S | 30 | 19 | 1 | 2 |
| SBNA | 3 | 34 | 1 | 1 |
| NS | 5 | 4 | 4 | 3 |
| U | 0 | 0 | 0 | 0 |

**Supplementary Table S2.** Selection of adjudicated-supported codes by coder, arm and list membership. Percentage of strictly supported cells the coder recorded, among the charts on which the coder worked in that arm. Each coder worked unaided on 28 to 29 charts and assisted on 21 to 22 of the 50; 20 charts were adjudicated. Out = code absent from the candidate list; In = present.

| Coder | Out, unaided | Out, assisted | In, unaided | In, assisted | Unaided list gap | Assisted effect, out | Assisted effect, in |
|---|---|---|---|---|---|---|---|
| C01 | 23.7 | 9.1 | 32.0 | 51.7 | +8.3 | -14.6 | +19.7 |
| C02 | 56.1 | 46.2 | 55.9 | 76.7 | -0.2 | -9.9 | +20.8 |
| C03 | 48.7 | 67.9 | 72.3 | 82.4 | +23.6 | +19.1 | +10.1 |
| C04 | 63.2 | 62.1 | 77.5 | 85.6 | +14.3 | -1.1 | +8.1 |
| C05 | 59.5 | 64.0 | 76.2 | 81.5 | +16.7 | +4.5 | +5.3 |
| C06 | 64.7 | 63.6 | 81.4 | 82.1 | +16.7 | -1.1 | +0.7 |
| C07 | 61.8 | 63.6 | 88.3 | 80.0 | +26.6 | +1.9 | -8.3 |

**Supplementary Table S3.**
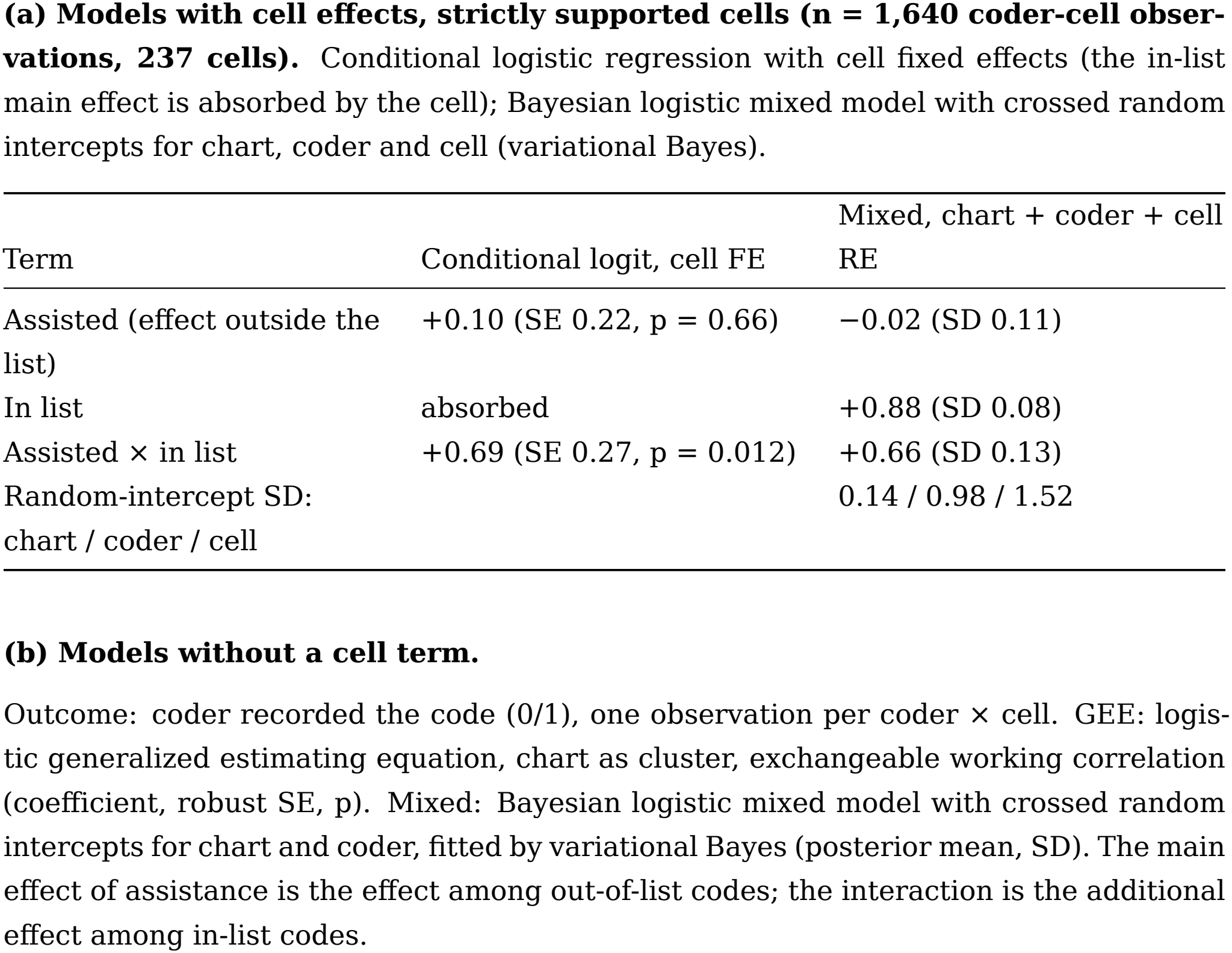
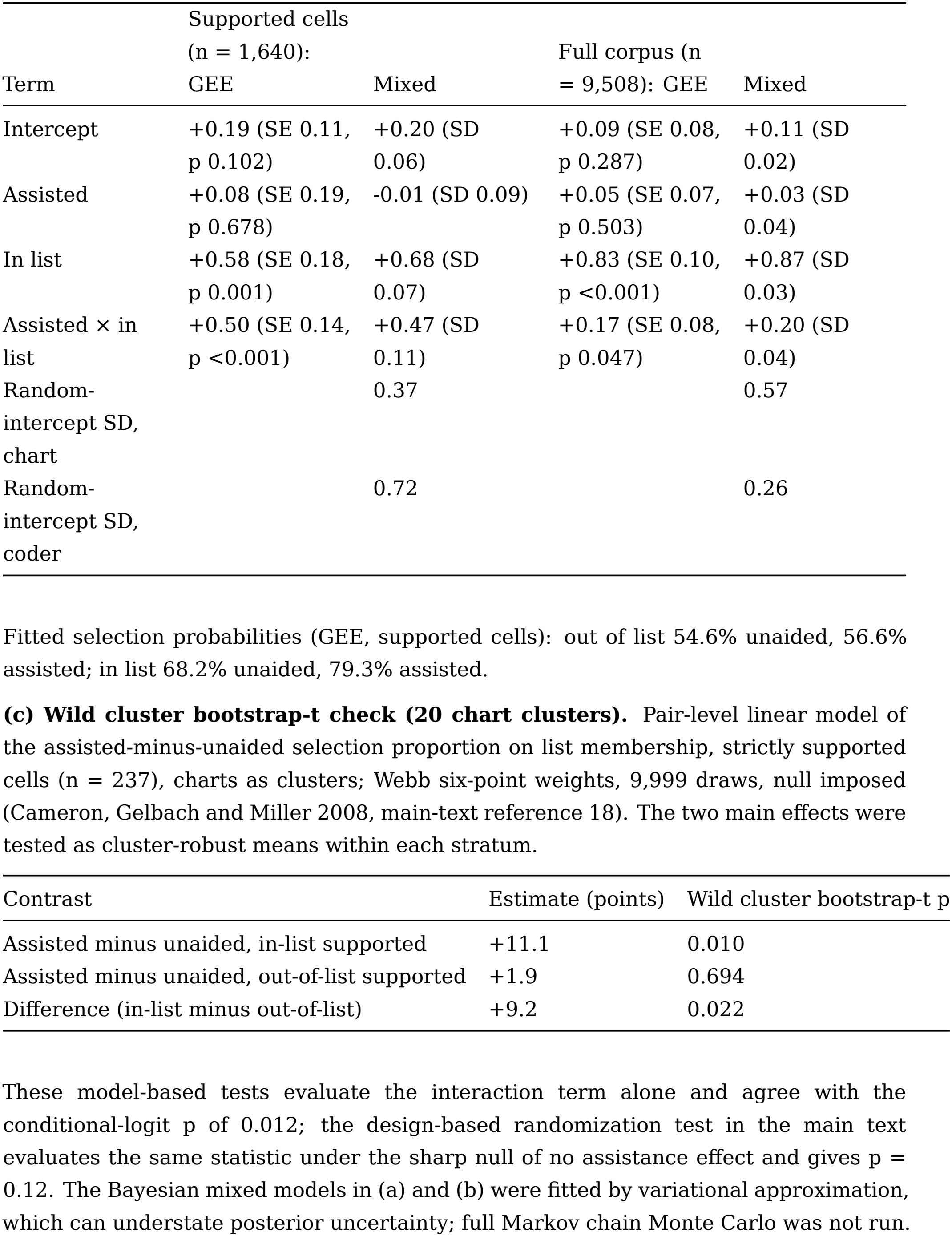
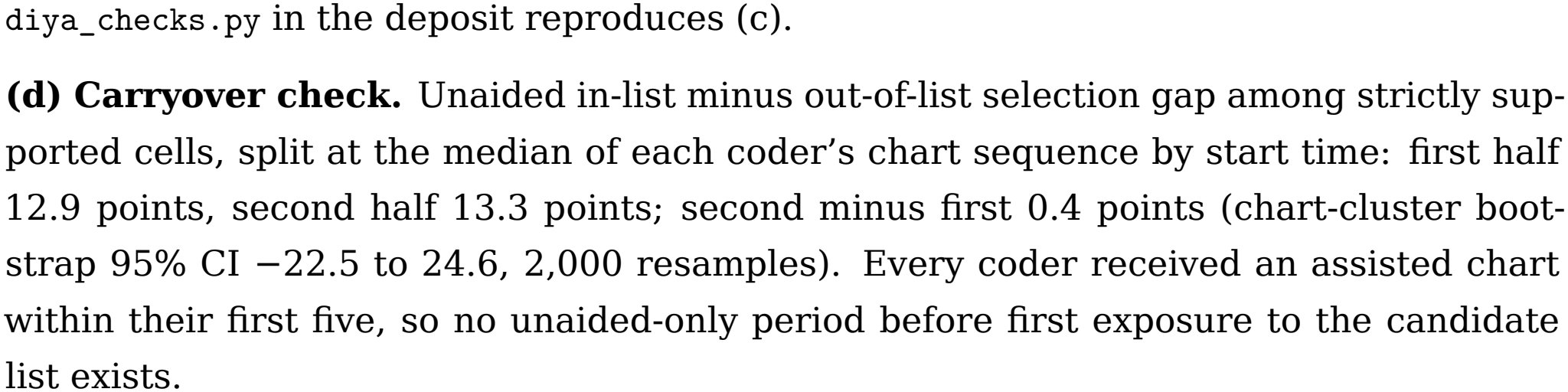
Coder-level logistic models of selection.

| **(a) Models with cell effects, strictly supported cells (n = 1,640 coder-cell obser-vations, 237 cells).** Conditional logistic regression with cell fixed effects (the in-list main effect is absorbed by the cell); Bayesian logistic mixed model with crossed random intercepts for chart, coder and cell (variational Bayes). |  |  |  |  |
| Term | Conditional logit, cell FE | Mixed, chart + coder + cell RE |  |  |
|---|---|---|---|---|
| Assisted (effect outside the list) | +0.10 (SE 0.22, p = 0.66) | −0.02 (SD 0.11) |  |  |
| In list | absorbed | +0.88 (SD 0.08) |  |  |
| Assisted × in list | +0.69 (SE 0.27, p = 0.012) | +0.66 (SD 0.13) |  |  |
| Random-intercept SD: chart / coder / cell |  | 0.14 / 0.98 / 1.52 |  |  |
| **(b) Models without a cell term.** |  |  |  |  |
| Outcome: coder recorded the code (0/1), one observation per coder × cell. GEE: logis-tic generalized estimating equation, chart as cluster, exchangeable working correlation (coefficient, robust SE, p). Mixed: Bayesian logistic mixed model with crossed random intercepts for chart and coder, fitted by variational Bayes (posterior mean, SD). The main effect of assistance is the effect among out-of-list codes; the interaction is the additional effect among in-list codes. |  |  |  |  |
| Term | Supported cells (n = 1,640): GEE | Mixed | Full corpus (n = 9,508): GEE | Mixed |
| Intercept | +0.19 (SE 0.11, p 0.102) | +0.20 (SD 0.06) | +0.09 (SE 0.08, p 0.287) | +0.11 (SD 0.02) |
| Assisted | +0.08 (SE 0.19, p 0.678) | -0.01 (SD 0.09) | +0.05 (SE 0.07, p 0.503) | +0.03 (SD 0.04) |
| In list | +0.58 (SE 0.18, p 0.001) | +0.68 (SD 0.07) | +0.83 (SE 0.10, p <0.001) | +0.87 (SD 0.03) |
| Assisted × in list | +0.50 (SE 0.14, p <0.001) | +0.47 (SD 0.11) | +0.17 (SE 0.08, p 0.047) | +0.20 (SD 0.04) |
| Random-intercept SD, chart |  | 0.37 |  | 0.57 |
| Random-intercept SD, coder |  | 0.72 |  | 0.26 |
| Fitted selection probabilities (GEE, supported cells): out of list 54.6% unaided, 56.6% assisted; in list 68.2% unaided, 79.3% assisted. |  |  |  |  |
| **(c) Wild cluster bootstrap-t check (20 chart clusters).** Pair-level linear model of the assisted-minus-unaided selection proportion on list membership, strictly supported cells (n = 237), charts as clusters; Webb six-point weights, 9,999 draws, null imposed (Cameron, Gelbach and Miller 2008, main-text reference 18). The two main effects were tested as cluster-robust means within each stratum. |  |  |  |  |
| Contrast | Estimate (points) | Wild cluster bootstrap-t p |  |  |
| Assisted minus unaided, in-list supported | +11.1 | 0.010 |  |  |
| Assisted minus unaided, out-of-list supported | +1.9 | 0.694 |  |  |
| Difference (in-list minus out-of-list) | +9.2 | 0.022 |  |  |

These model-based tests evaluate the interaction term alone and agree with the conditional-logit p of 0.012; the design-based randomization test in the main text evaluates the same statistic under the sharp null of no assistance effect and gives p = 0.12. The Bayesian mixed models in (a) and (b) were fitted by variational approximation, which can understate posterior uncertainty; full Markov chain Monte Carlo was not run. diya\_checks.py in the deposit reproduces (c).
**(d) Carryover check.** Unaided in-list minus out-of-list selection gap among strictly supported cells, split at the median of each coder’s chart sequence by start time: first half 12.9 points, second half 13.3 points; second minus first 0.4 points (chart-cluster bootstrap 95% CI −22.5 to 24.6, 2,000 resamples). Every coder received an assisted chart within their first five, so no unaided-only period before first exposure to the candidate list exists.

### Supplementary Methods. Randomization inference

#### The allocation mechanism

The randomisation schedule was generated on 3 August 2026 (seed 20260803) and frozen before coding; the file carries the instruction that the arm column must not be edited and that an assignment a coder cannot complete is left blank, not reassigned. The design places the 35 possible four-coder unaided subsets of the seven coders in a uniformly random order over charts 1 to 35; charts 36 to 50 receive the subsets of charts 1 to 15 again in the same order. The 350 executed arm labels in the assignment records match the frozen schedule exactly (coder labels in the schedule are a fixed permutation of the pseudonyms used in this paper). Under this mechanism each coder is unaided on exactly 20 of charts 1 to 35 and on between 0 and 15 of charts 36 to 50; the realized schedule gave every coder 28 or 29 unaided charts, a balance that occurs in about 1.4% of random orderings. The study team confirms the schedule was accepted as drawn, with no balance acceptance step, so the unconditioned ordering distribution is the design’s own reference set and is primary; the balance-conditioned analysis is reported as a sensitivity.

#### Primary reference set (design-based)

The 35 subsets were re-ordered uniformly at random and assigned to the 35 chart slots (20 single charts and 15 pairs of charts that share a subset), 200,000 draws, seed 2026. Selections were held fixed and coder-charts with no returned code set stayed absent. Every draw holds each coder’s selections fixed and re-assigns arm, so all three tests are evaluated under the sharp null of no assistance effect for any coder on any chart; the interaction p-value asks whether a difference between strata this large could arise under that null, and does not separately test the narrower null of equal, non-zero assistance effects in the two strata. For every draw the three statistics of the main text were recomputed from the strictly supported adjudicated cells: the mean over cells of the assisted-minus-unaided selection proportion among in-list cells, the same among out-of-list cells, and their difference. Two-sided p is the proportion of draws with an absolute statistic at least as large as observed: in-list 0.003, out-of-list 0.73, difference 0.12. 95% randomization-null reference ranges (the central 95% of the simulated null distribution, 2.5th to 97.5th percentiles; these are not confidence intervals for the observed effects): in-list −7.8 to 7.5, out-of-list −10.0 to 9.8, difference −11.4 to 11.3.

#### Sensitivity 1: conditioned on the realized balance

Restricting the same draws to orderings in which every coder is assisted on 21 or 22 charts (2,735 of 200,000, 1.4%): in-list p = 0.001, out-of-list 0.72, difference 0.12. Monte Carlo resolution at 2,735 accepted draws is about 0.0004. This is a sensitivity analysis: the schedule was not selected for balance.

#### Sensitivity 2: uniform over all allocations with the observed margins

This reference set, used in earlier drafts, treats every 50 × 7 matrix with three assisted per chart and the observed per-coder counts as equally likely, which is a larger set than the design generates. It was sampled by a Markov chain of checkerboard swaps: at each step a pair of charts and a pair of coders is drawn uniformly; if the 2 × 2 submatrix has one assisted and one unaided in each row and column the two allocations are exchanged, otherwise the state is unchanged. The proposal is symmetric, so the chain is a symmetric random walk on the valid matrices, aperiodic and irreducible (S1), with a uniform stationary distribution; a descriptive uniformity check on an enumerable 6 × 4 case (1,860 valid matrices; 200,000 thinned draws) visited every matrix with frequencies between 0.63 and 1.33 of the uniform expectation. Five chains from dispersed starts (mean Hamming distance 176 of 350 entries from the observed allocation), 50,000 burn-in proposals, 10,000 draws per chain thinned by 100 (50,000 pooled); acceptance 0.169, lag-1 autocorrelation 0.67, effective sample size about 2,090 per chain, R-hat 1.000 for all three statistics. Pooled p: in-list 0.004 (by chain 0.003 to 0.004), out-of-list 0.74, difference 0.13. A within-chart-only permutation (10,000 independent draws, ignoring the coder balance) gives 0.007, 0.75 and 0.13.

All reference sets agree: the in-list effect is unlikely under the null, the out-of-list effect is not, and the difference between them has p between 0.12 and 0.13. The reference set was fixed by the design, not chosen by result. `ri_design.py`, `ri_chain.py`, `toy_uniform.py` and `small_cluster_cellmean.py` in the deposit reproduce the values.

**Supplementary Table S4.**
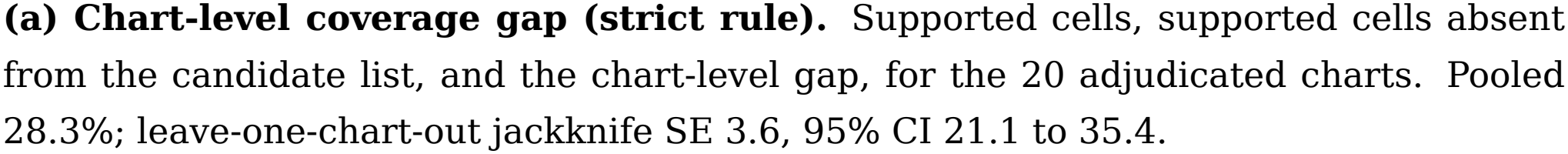
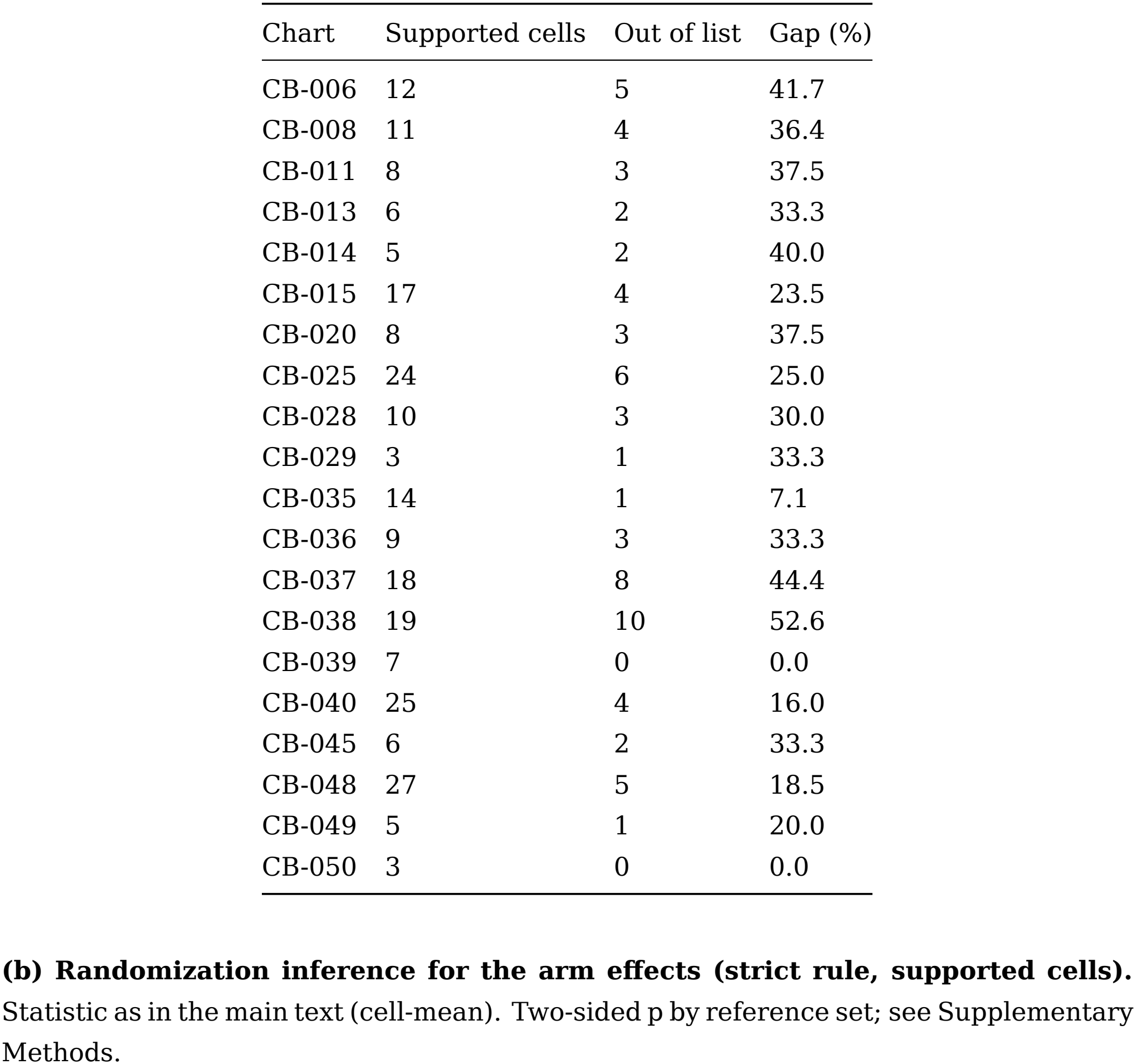
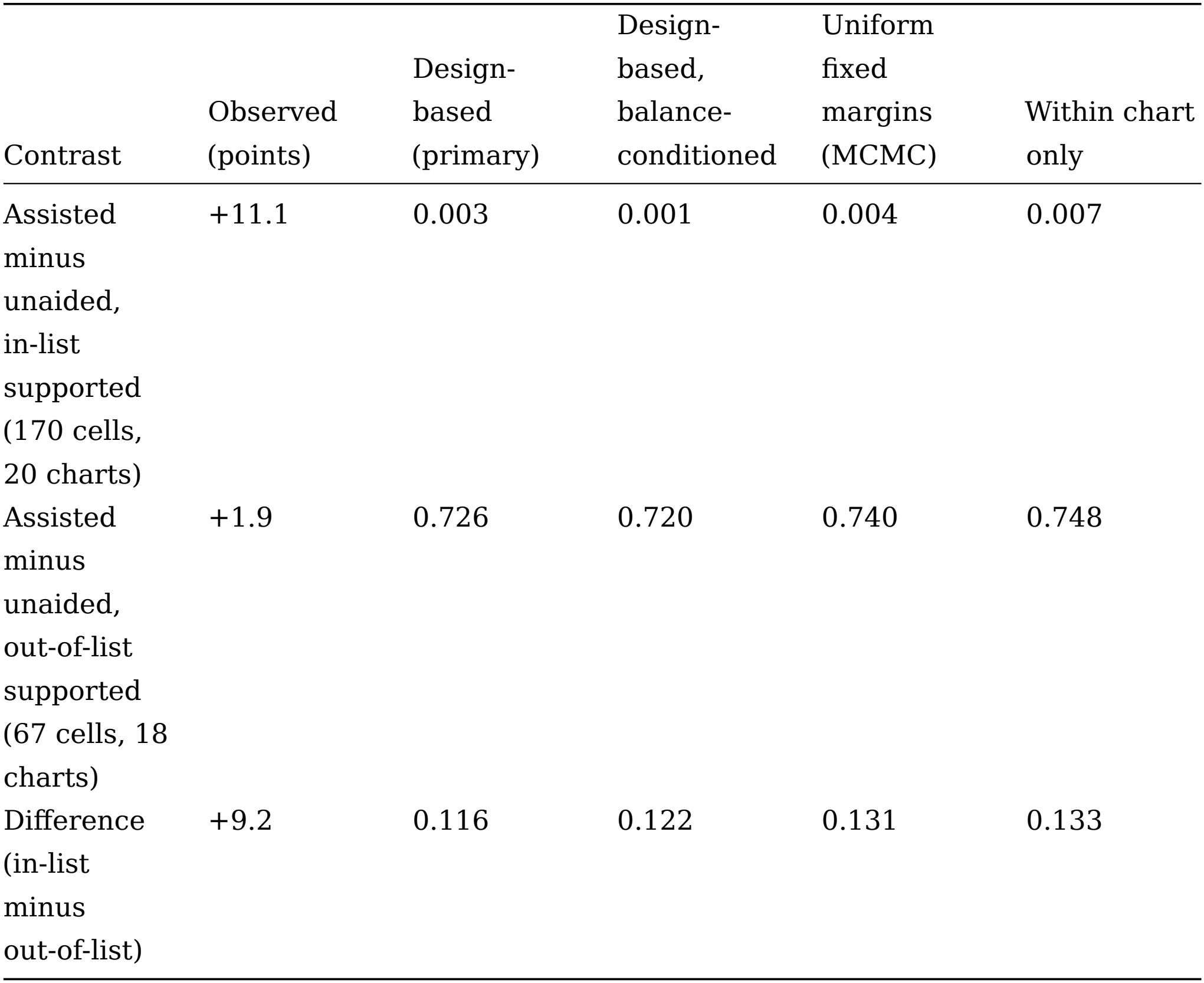
Small-cluster checks.

| Chart | Supported cells | Out of list | Gap (%) |  |  |
|---|---|---|---|---|---|
| CB-006 | 12 | 5 | 41.7 |  |  |
| CB-008 | 11 | 4 | 36.4 |  |  |
| CB-011 | 8 | 3 | 37.5 |  |  |
| CB-013 | 6 | 2 | 33.3 |  |  |
| CB-014 | 5 | 2 | 40.0 |  |  |
| CB-015 | 17 | 4 | 23.5 |  |  |
| CB-020 | 8 | 3 | 37.5 |  |  |
| CB-025 | 24 | 6 | 25.0 |  |  |
| CB-028 | 10 | 3 | 30.0 |  |  |
| CB-029 | 3 | 1 | 33.3 |  |  |
| CB-035 | 14 | 1 | 7.1 |  |  |
| CB-036 | 9 | 3 | 33.3 |  |  |
| CB-037 | 18 | 8 | 44.4 |  |  |
| CB-038 | 19 | 10 | 52.6 |  |  |
| CB-039 | 7 | 0 | 0.0 |  |  |
| CB-040 | 25 | 4 | 16.0 |  |  |
| CB-045 | 6 | 2 | 33.3 |  |  |
| CB-048 | 27 | 5 | 18.5 |  |  |
| CB-049 | 5 | 1 | 20.0 |  |  |
| CB-050 | 3 | 0 | 0.0 |  |  |
| Contrast | Observed (points) | Design-based (primary) | Design-based, balance-conditioned | Uniform fixed margins (MCMC) | Within chart only |
| Assisted minus unaided, in-list supported (170 cells, 20 charts) | +11.1 | 0.003 | 0.001 | 0.004 | 0.007 |
| Assisted minus unaided, out-of-list supported (67 cells, 18 charts) | +1.9 | 0.726 | 0.720 | 0.740 | 0.748 |
| Difference (in-list minus out-of-list) | +9.2 | 0.116 | 0.122 | 0.131 | 0.133 |

**Supplementary Table S5.** Coder-by-arm assignments and empty assignments. Each coder was assigned all 50 charts; arm was randomized within chart (three assisted, four unaided per chart). An empty assignment is one that returned no final code set (a review uploaded without the submit step, or not completed) and was excluded from analysis (13 of 350); per the frozen schedule such assignments were left blank and not reassigned or completed after the fact.

| Coder | Assisted charts | Unaided charts | Empty, assisted | Empty, unaided |
|---|---|---|---|---|
| C01 | 21 | 29 | 4 | 3 |
| C02 | 22 | 28 | 0 | 0 |
| C03 | 21 | 29 | 0 | 0 |
| Coder | Assisted charts | Unaided charts | Empty, assisted | Empty, unaided |
| C04 | 22 | 28 | 0 | 2 |
| C05 | 21 | 29 | 2 | 0 |
| C06 | 21 | 29 | 0 | 1 |
| C07 | 22 | 28 | 1 | 0 |
| Total | 150 | 200 | 7 | 6 |

**Supplementary Table S6.** Arm effects under alternative cell universes (strict rule) Chart-level cluster bootstrap intervals, 4,000 resamples.

| Universe | Supported cells | Out-of-list effect | In-list effect | Difference |
|---|---|---|---|---|
| All 421 adjudicated cells | 237 | +1.9 (−6.8 to 11.4) | +11.1 (3.5 to 17.7) | +9.2 (1.5 to 16.2) |
| 383 contested cells only | 204 | +2.1 (−7.9 to 13.1) | +13.1 (4.7 to 20.5) | +11.0 (2.3 to 19.0) |
| Cells recorded by two or more coders | 198 | +2.3 (−8.6 to 14.8) | +12.1 (3.1 to 20.6) | +9.8 (1.5 to 16.9) |
| Cells recorded in both arms | 191 | +1.1 (−9.0 to 13.7) | +13.4 (3.5 to 22.3) | +12.3 (1.7 to 20.9) |
| Excluding the three six-coder charts (17 charts) | 218 | +1.8 (−7.6 to 11.7) | +12.1 (5.2 to 18.5) | +10.3 (3.4 to 16.6) |
| Excluding coder C01 (7 of 13 empty assignments) | 237 | +2.7 (−6.7 to 13.5) | +8.6 (2.7 to 13.4) | +5.9 (−5.0 to 15.7) |

### Supplementary Methods. External coverage check on CodiEsp

#### Data

CodiEsp-D test set: 250 Spanish clinical case reports with 2,842 expert-assigned ICD-10-CM diagnosis codes (CodiEsp v4 release).^S2^

#### Model outputs

Per-code test-set probabilities released by López-García et al. for six fine-tuned transformer models (mBERT, BETO, XLM-R and clinical-domain variants including BETO-Galén), five random seeds each;^S3^ no model was run for this study.

#### Procedure

Document-level scores were taken as the maximum over sentence fragments, as in the source work, and averaged over seeds. The label space was rebuilt as the 2,194 codes present in the training and development sets; expert codes outside it (403 of 2,842, 14.2%) cannot be proposed at any list length and were counted as missed at every K. The coverage gap at list size K is the share of expert codes not among a document’s top-K ranked codes. Intervals are case-level cluster bootstraps (2,000 resamples). The median rank of expert-assigned codes was 7, confirming the alignment of outputs to labels. `codiesp_coverage.py` and `codiesp_figure.py` in the deposit reproduce the values.

**Supplementary Table S7.**
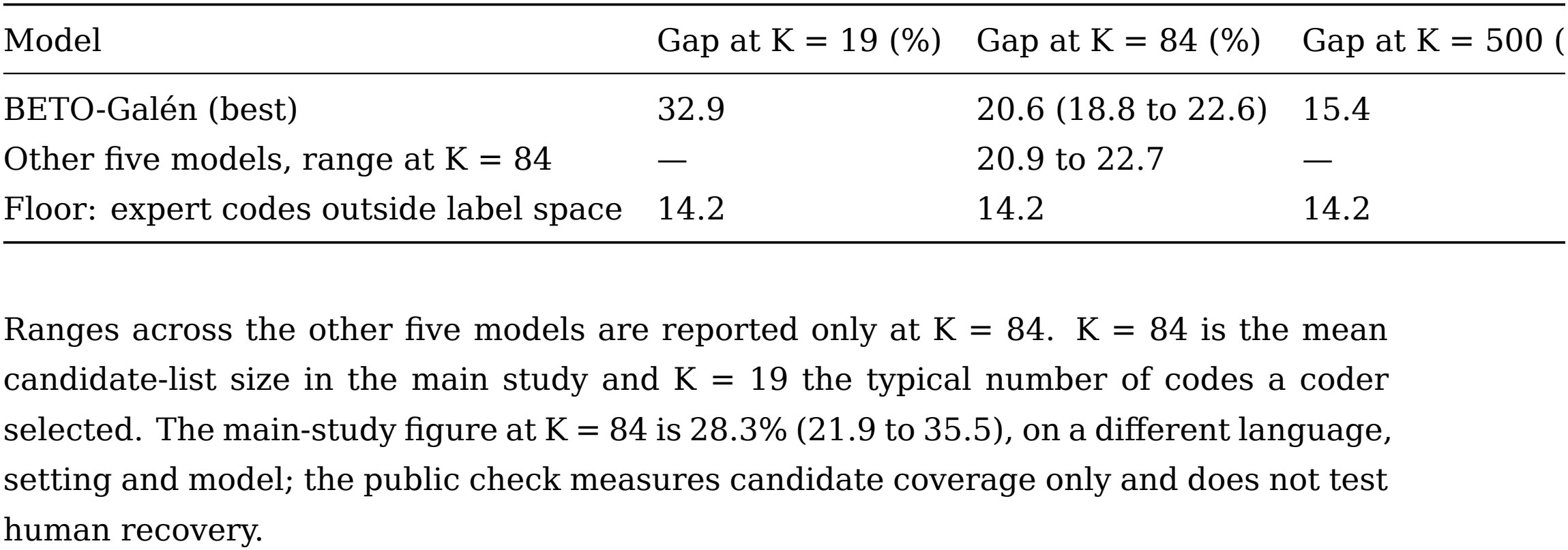
Coverage gap by model and list size, CodiEsp-D test set.

| Model | Gap at K = 19 (%) | Gap at K = 84 (%) | Gap at K = 500 ([illegible] |
|---|---|---|---|
| BETO-Galén (best) | 32.9 | 20.6 (18.8 to 22.6) | 15.4 |
| Other five models, range at K = 84 | — | 20.9 to 22.7 | — |
| Floor: expert codes outside label space | 14.2 | 14.2 | 14.2 |

Ranges across the other five models are reported only at K = 84. K = 84 is the mean candidate-list size in the main study and K = 19 the typical number of codes a coder selected. The main-study figure at K = 84 is 28.3% (21.9 to 35.5), on a different language, setting and model; the public check measures candidate coverage only and does not test human recovery.

